# Pre-diagnostic blood DNA methylation signatures associated with lung cancer risk in never-smoking women

**DOI:** 10.64898/2026.12.29.26371705

**Authors:** Mohammad L. Rahman, Xiao-Ou Shu, Wei Hu, Batel Blechter, Lauren M. Hurwitz, Jianxin Shi, Andres Cardenas, Hyokyoung G. Hong, Qiuyin Cai, Gong Yang, Hui Cai, Jirong Long, Sophia Guo, Yu-Tang Gao, David C. Christiani, Nathaniel Rothman, Charles E. Breeze, Wei Zheng, Jason Y.Y. Wong, Qing Lan

## Abstract

**Background:** Lung cancer in never-smokers disproportionately affects women, particularly in East Asia, yet its biological mechanisms remain unclear. Prospective epigenome-wide studies have focused largely on smokers. We examined whether pre-diagnostic blood DNA methylation (DNAm) identifies molecular signatures of lung cancer in never-smoking women.

**Methods:** In a nested case-control study within the Shanghai Women’s Health Study (n=74,941), we profiled blood DNAm (Illumina MethylationEPICv1) in 686 never-smoking women with incident lung cancer and 683 matched controls. We evaluated differentially methylated positions (DMPs) and regions (DMRs), cell type-specific associations, and epigenetic age acceleration with lung cancer risk.

**Results:** We identified 44 DMPs associated with lung cancer at a false discovery rate (FDR)<0.05; seven reached Bonferroni significance (P<7.22×10^-8^). Hypomethylation at cg09082427 (*NSMF*; P=3.09×10-8), a CpG previously found hypomethylated with arsenic exposure in blood, was associated with increased risk. A DMR spanning *NSMF/NELF* was also identified, and three other CpGs hypomethylated with arsenic exposure were likewise hypomethylated in cases (P<0.05). Hypermethylation at cg06223767 (*IRF4*; P=3.64×10^-8^), in a CpG island within a regulatory element at the 5’ end of the gene, was supported by a DMR; *IRF4* is a lung cancer susceptibility locus in cross-ancestry GWAS. Cell type-specific analysis identified 40 CpGs (FDR<0.05), mostly hypermethylated in natural killer cells, with the strongest association in monocytes (cg16306070; *P*=2.79×10^-10^). Several epigenetic age acceleration measures were associated with higher risk.

**Conclusions:** Pending replication, these findings suggest roles for environmental exposure, epigenetic alterations at genetic susceptibility loci, immune dysregulation, and biological aging in lung cancer development among never-smoking East Asian women.

**What is already known on this topic:** Lung cancer in never-smokers disproportionately affects East Asian women, and its biological mechanisms remain unclear. Prospective epigenome-wide association studies of blood DNA methylation have mostly involved smokers, so risk signatures in never-smokers are poorly defined.

**What this study adds:** In 686 never-smoking women with incident lung cancer and 683 matched controls, pre-diagnostic blood methylation differed at 44 CpGs (FDR<0.05), seven at Bonferroni significance. Two of these, at *NSMF/NELF* (previously linked to arsenic exposure) and *IRF4* (a lung cancer GWAS locus), were supported by concordant differentially methylated regions. Signals in natural killer cells and monocytes and accelerated epigenetic ageing were also associated with risk.

**How this study might affect research, practice or policy:** If replicated, these hypothesis-generating findings identify exposure-related, immune and ageing pathways to examine in never-smokers and could inform future risk stratification.

## Introduction

Lung cancer is the leading cause of cancer death worldwide.^1^ Up to 25% of cases globally, and about 50% in East Asia, occur in never-smokers,^2^ about two-thirds of them women.^3^ In China, smoking accounts for an estimated 12.5% of lung cancers in women, versus 57.5% in men and over 80% in the UK and US.^4^ Lung cancer in never-smokers is predominantly adenocarcinoma and differs from tobacco-associated disease in molecular profile and treatment response,^5^ yet its causes remain poorly understood.

Peripheral blood DNA methylation (DNAm) integrates genetic influences and cumulative environmental exposures into a stable signal that can be measured years before diagnosis. Prospective epigenome-wide association studies (EWAS) of pre-diagnostic blood have linked CpG sites to lung cancer risk, most notably in *AHRR*,^6–9^ but were conducted mainly in European-ancestry populations with high smoking prevalence. Never-smokers were a small minority, and no locus reached epigenome-wide significance within this subgroup.

East Asian never-smokers remain underrepresented in these studies.^10^ Their exposures range from household solid-fuel combustion in rural areas to ambient, traffic-related and occupational pollution in cities.^11^ ^12^ Although these sources share combustion-derived carcinogens with tobacco smoke, household air pollution has been linked to DNAm changes that only partly overlap smoking signatures in East Asian never-smokers,^13^ so tobacco-derived markers may incompletely capture risk in this population. Our earlier study of oral rinse DNAm in 163 never-smokers in Shanghai suggested site-specific epigenomic dysregulation and accelerated epigenetic aging,^14^ but oral epithelial findings are not directly comparable with blood-based EWAS, limiting integration with prior literature.

To address this gap, we conducted, to our knowledge, the largest prospective blood-based EWAS of lung cancer in never-smokers to date, using pre-diagnostic blood from 1,369 women in the Shanghai Women’s Health Study, to characterize the epigenetic architecture of lung cancer risk in the absence of active smoking.

## Methods

### Study Population

We conducted a nested case-control study within the prospective Shanghai Women’s Health Study (SWHS; recruited 1996–2000, n=74,941; participation rate 92.7%), described previously.^15^ Baseline in-person interviews collected demographic, lifestyle, dietary, and environmental and occupational information, and 75.8% of participants provided a blood sample. Incident cancers were identified through biennial in-person surveys and annual linkage to the Shanghai Cancer Registry and Vital Statistics Unit. Lung cancer diagnoses were identified using International Classification of Diseases, Ninth Revision (ICD-9) code 162. Cases were restricted to lifelong never-smokers. Each case was matched by risk-set sampling to a control who was alive and cancer-free at the case’s diagnosis, on date of birth (±2 years) and date of blood collection (±3 months). All participants gave written informed consent, and the study was approved by the institutional review boards of the Shanghai Cancer Institute and Vanderbilt University (OH98CN006).

#### DNA methylation profiling

We measured genome-wide DNAm in baseline blood using the Illumina Infinium MethylationEPIC v1 BeadChip. Raw IDAT files were processed with ChAMP package in R. Quality control removed probes with poor detection (P>0.01) or low bead count, SNP overlap, cross-hybridization, non-CpG probes and sex-chromosome probes, leaving 692,282 CpGs in 1,369 participants (686 cases, 683 controls; Supplementary Methods). Beta values were normalized with the beta-mixture quantile (BMIQ) method. We estimated leukocyte proportions (B, NK, CD4D□T and CD8^+^ T cells, monocytes, granulocytes) with EpiDISH and a blood reference panel (Supplemental Figure 1),^16^ corrected for slide as a batch effect with ComBat, and captured residual technical variation with surrogate variables (SVs).

### Statistical analysis

#### Epigenome-wide association analysis

We identified differentially methylated positions (DMPs) using robust linear regression (MM-estimation, MASS package) with methylation M-values as the outcome and heteroscedasticity-consistent standard errors. Models adjusted for age, body mass index (BMI), education, estimated cell-type proportions (B, NK, CD4D□T and CD8D□T cells and monocytes; granulocytes as reference) and seven SVs, selected by a residual-variance elbow criterion (Supplemental Figure 2) and stabilization of the genomic inflation factor (λ). Estimates, standard errors and P values were corrected for bias and inflation using BACON,^17^ which estimates an empirical null distribution. Significance was defined by Bonferroni correction (P<7.22×10^-^ □ ; 692,282 CpGs) and Benjamini-Hochberg false discovery rate (FDR<0.05) on BACON-corrected P values. Significant CpGs were annotated to genomic features.

To address reverse causation, we repeated the analysis excluding cases diagnosed within two years of blood collection (lag-2) and stratified by time to diagnosis (median 10.1 years). For FDR-significant CpGs, conditional logistic regression within matched risk sets estimated odds ratios per one-standard-deviation increase in M-value, which under risk-set sampling approximate Cox hazard ratios.

#### Regional and functional analyses

We identified differentially methylated regions (DMRs) with DMRcate (v3.6.0) using limma models with the same covariates and SVs. CpG statistics were smoothed and consecutive significant CpGs merged into regions of at least three CpGs; regions with Fisher P<0.05 (corrected for multiple testing) were considered significant. We assessed tissue- and cell type-specific regulatory enrichment of top CpGs with eFORGE v2.0, and pathway enrichment of annotated genes with Ingenuity Pathway Analysis IPA; QIAGEN Inc.). We included pathways with a nominal p-value < 0.05, and considered pathways with FDR < 0.20 as noteworthy for exploratory interpretation.

#### Cell type–specific analysis

We applied CellDMC in EpiDISH (v2.10.0)^18^ ^19^ to the ComBat-corrected beta-value matrix, modeling the interaction between each estimated cell-type fraction (B, NK, CD4D T and CD8D T cells, monocytes, granulocytes) and case–control status, adjusting for age, BMI, education and seven SVs. We assessed significance within each cell type by BH-FDR and Bonferroni correction across 692,282 CpGs. Associations at FDR<0.05 were refitted after excluding influential observations (Cook’s D>1) and considered robust if they remained nominally significant (P<0.05; Supplementary Methods).

#### Epigenetic age acceleration

We estimated epigenetic age using the Horvath online calculator for six clocks (HorvathAge, HannumAge, PhenoAge, GrimAge, GrimAge2 and Skin & Blood Age).^20^ Age acceleration was the residual from regressing clock age on chronological age at blood draw (positive values indicate faster biological aging). We also derived intrinsic (IEAA) and extrinsic (EEAA) acceleration for the Horvath and Hannum clocks. Associations with lung cancer were estimated by conditional logistic regression within matched sets (per one-year increase), adjusted for age, BMI, education and leukocyte proportions, and stratified by time to diagnosis.

All statistical analyses were performed in R (v4.5.1).

## Results

### Participant characteristics

The analytic sample comprised 686 cases and 683 controls. Cases and controls were similar in mean age at blood draw (56.2 vs 56.4 years) and BMI (24.3 vs 24.6 kg/m²; Table 1). The median time from blood draw to diagnosis was 10.1 years (IQR 5.9 to 13.5), and 395 cases (58%) had adenocarcinoma.

**Table 1.** Participant characteristics by case-control status in the Shanghai Women’s Health Study (SWHS)

| Characteristics | Cases<br>(n = 686) | Controls<br>(n = 683) |
|---|---|---|
| Age, years | 56.24 (8.85) | 56.36 (8.88) |
| Body mass index, kg/m² | 24.32 (3.45) | 24.64 (3.45) |
| Education, n (%) |  |  |
| No formal education | 99 (14.4) | 91 (13.3) |
| Elementary school | 160 (23.3) | 149 (21.8) |
| Junior high school | 206 (30.0) | 205 (30.0) |
| High school | 221 (32.2) | 238 (34.8) |
| Vocational / professional | - | - |
| College or above | - | - |
| Years, blood draw to diagnosis | 10.07 [5.77, 13.45] | - |
| Adenocarcinoma, n (%) | 395 (59.7) | - |
| Estimated cell type proportions |  |  |
| Granulocytes | 0.62 (0.11) | 0.61 (0.12) |
| Monocytes | 0.07 (0.03) | 0.07 (0.03) |
| CD4+ T cells | 0.15 (0.06) | 0.16 (0.06) |
| CD8+ T cells | 0.03 (0.04) | 0.03 (0.04) |
| NK cells | 0.07 (0.05) | 0.08 (0.06) |
| B cells | 0.05 (0.03) | 0.05 (0.03) |

Continuous variables are presented as mean (SD), except years from blood draw to diagnosis and years from interview to diagnosis, which are presented as median [IQR]

### Single CpG analysis

The EWAS identified 44 DMPs at FDR<0.05 after BACON correction (λ_bacon_=1.034; Figure 1A, Table 2, Supplemental Table 1). Effect sizes were modest, ranging from -1.22% to 1.30% on the beta scale between cases and controls. The DMPs were distributed across gene regions and CpG island contexts, with over half in promoter-proximal regions (TSS200, TSS1500, first exon) and a substantial share in open sea regions (Figure 1B).

**Figure 1.**
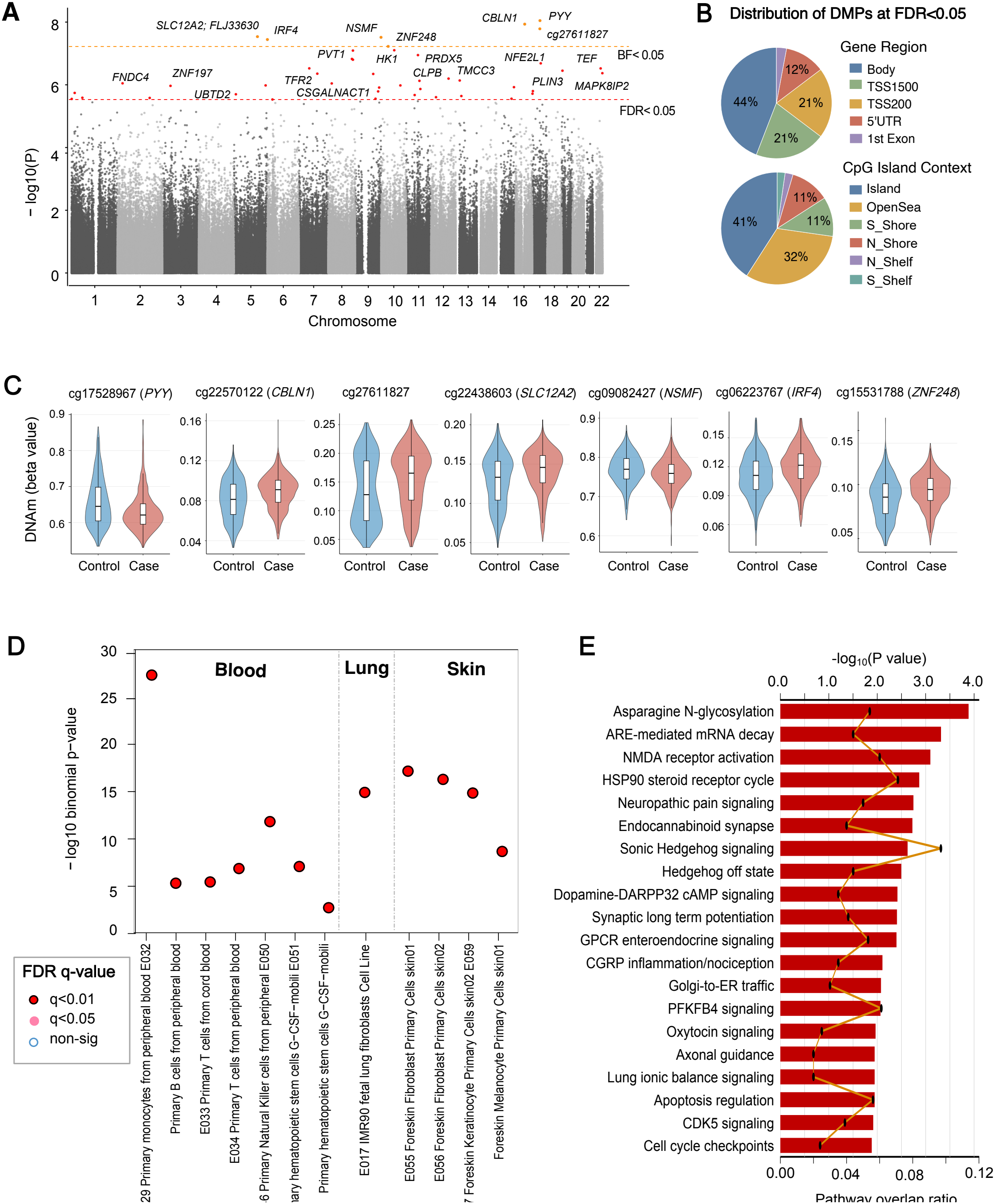
Epigenome-wide association analysis of blood DNA methylation and lung cancer risk in the Shanghai Women’s Health Study. **(A)** Manhattan plot of the primary epigenome-wide association study, showing CpG-level associations with lung cancer risk across autosomes. The y-axis shows -log□ □-transformed, BACON-corrected p-values. Red dashed lines indicate the Bonferroni and FDR < 0.05 significance thresholds; labeled CpGs correspond to the top-ranked loci. **(B)** Genomic annotation of the 44 differentially methylated probes (DMPs) associated with lung cancer at FDR < 0.05, by gene region (top) and CpG island context (bottom). **(C)** Violin plots of blood DNA methylation (beta value) by case-control status for the seven DMPs that reached Bonferroni significance. Boxplots are overlaid within each violin. CpG identifiers and annotated genes are shown above each panel. **(D)** eFORGE enrichment analysis of the top lung cancer-associated DMPs, showing cell type-specific enrichment within DNase I hypersensitivity site hotspots. The y-axis shows -log□ □-transformed binomial p-values; point color indicates FDR q-value category. **(E)** Ingenuity Pathway Analysis of canonical pathways enriched among genes annotated to lung cancer-associated differentially methylated regions (DMRs). Pathways are ranked by -log□ □-transformed Fisher’s exact test p-value, with higher values indicating stronger enrichment.

**Table 2.** Epigenome-Wide Association Results for Lung Cancer Risk in the Shanghai Women’s Health Study (Bonferroni adjusted *P*< 0.05)

| **probeID** | **coefficient (m-value)** | **SE** | **P (bacon)** | **BH-FDR** | **P (Bonferroni)** | **CHR** | **Position** | **Relation to Island** | **Gene** | **Gene group** |
|---|---|---|---|---|---|---|---|---|---|---|
| cg17528967 | -0.081 | 0.014 | 9.09E-09 | 3.83E-03 | 6.29E-03 | 17 | 42032747 | S_Shore | *PYY* | 5'UTR |
| cg22570122 | 0.071 | 0.012 | 1.18E-08 | 3.83E-03 | 8.16E-03 | 16 | 49315822 | Island | *CBLN1* | TSS200 |
| cg27611827 | 0.127 | 0.022 | 1.66E-08 | 3.83E-03 | 1.15E-02 | 17 | 41392569 | N_Shore |  |  |
| cg22438603 | 0.080 | 0.014 | 2.95E-08 | 4.20E-03 | 2.04E-02 | 5 | 127418940 | Island | *SLC12A2; FLJ33630* | TSS1500 |
| cg09082427 | -0.087 | 0.016 | 3.09E-08 | 4.20E-03 | 2.14E-02 | 9 | 140349184 | S_Shore | *NSMF* | Body |
| cg06223767 | 0.062 | 0.011 | 3.64E-08 | 4.20E-03 | 2.52E-02 | 6 | 393616 | Island | *IRF4* | Body |
| cg15531788 | 0.088 | 0.016 | 6.02E-08 | 5.96E-03 | 4.17E-02 | 10 | 38146671 | Island | *ZNF248* | TSS200 |

Robust linear regressions on M-values were adjusted for age, BMI, education, estimated leukocyte proportions, and seven surrogate variables.
Estimates (β), standard errors, and p-values were corrected for bias and inflation using the bacon method.
Bonferroni-corrected p-values were calculated on bacon-corrected p-values based on 692,282 tested CpG sites.
List of 44 EWAS hits at BH-FDR<0.05 are presented in Supplemental Table 1

Seven DMPs reached Bonferroni significance (P<7.22×10^-^□): two hypomethylated (cg17528967, *PYY*; cg09082427, *NSMF*) and five hypermethylated (cg22570122, *CBLN1*; cg27611827; cg22438603, *SLC12A2*; cg15531788, *ZNF248*; cg06223767, *IRF4*) in cases (Figure 1C, Supplemental Figure 3). Hypomethylation at cg09082427 has previously been associated with higher arsenic exposure,^21^ and cg06223767 lies near *IRF4*, a susceptibility locus identified in a cross-ancestry lung cancer genome-wide association study (GWAS) meta-analysis.^22^

After excluding cases diagnosed within two years of blood collection (n= 145 cases excluded), 32 of the 44 DMPs retained the same direction and 20 remained significant at FDR<0.05. All seven Bonferroni-significant CpGs kept the same direction with comparable effect sizes; five remained FDR-significant and two were modestly attenuated (Supplemental Table 1). In conditional logistic regression, odds ratios for these seven DMPs ranged from 0.45 to 2.22 per standard deviation increase in M-value (Supplemental Table 2), with no significant methylation-by-follow-up interaction when stratified at the median time to diagnosis (10.1 years).

### Regional analysis

We identified 170 DMRs at Fisher P<0.05, corrected for multiple testing (Supplemental Table 3). The most significant overlapped *PAX8/PAX8-AS1* (10 CpGs; P=5.10×10□^1^□; mean Δβ=0.027), followed by *SNHG16* (4 CpGs; P=7.63×10□ □ ; Δβ=0.007) and *RNF39* (28 CpGs; P=7.82×10□ □; Δβ=-0.020). Mean Δβ across all DMRs ranged from -0.020 to 0.027, similar to the modest effects in a smoker-dominant prospective blood EWAS.^8^ Eight DMRs overlapped genes from the primary EWAS (*NSMF*, *IRF4*, *CBLN1*, *AURKAIP1*, *MYO1C*, *CTNS*, *MAPK8IP2*, *PVT1*), with concordant regional and single-CpG directions at seven. *NSMF/NELF* (10 CpGs; mean Δβ=-0.003; P=1.10×10□□) and *IRF4* (4 CpGs; mean Δβ=0.002; P=1.38×10□ □) were the most significant of these.

### NSMF/NELF DMR

Five of the 10 CpGs in this DMR were nominally associated with lung cancer (P<0.05; Figure 2A and 2B). Four were concordantly hypomethylated in cases (cg09082427, P=3.1×10□ □; cg12608784, P=2.0×10□□; cg09658504, P=9.3×10□□; cg04622454, P=1.0×10^-2^) and have been independently linked to hypomethylation with arsenic exposure.^21^ These CpGs were moderately to strongly correlated (r=0.44 to 0.77; Figure 2C, Supplemental Figure 4). The region overlaps a GeneHancer element with a high-confidence ("double elite") predicted interaction with *EHMT1* (Figure 2D), which encodes an H3K9 methyltransferase whose expression and H3K9 methylation increase with arsenic exposure.^23^ ^24^

**Figure 2.**
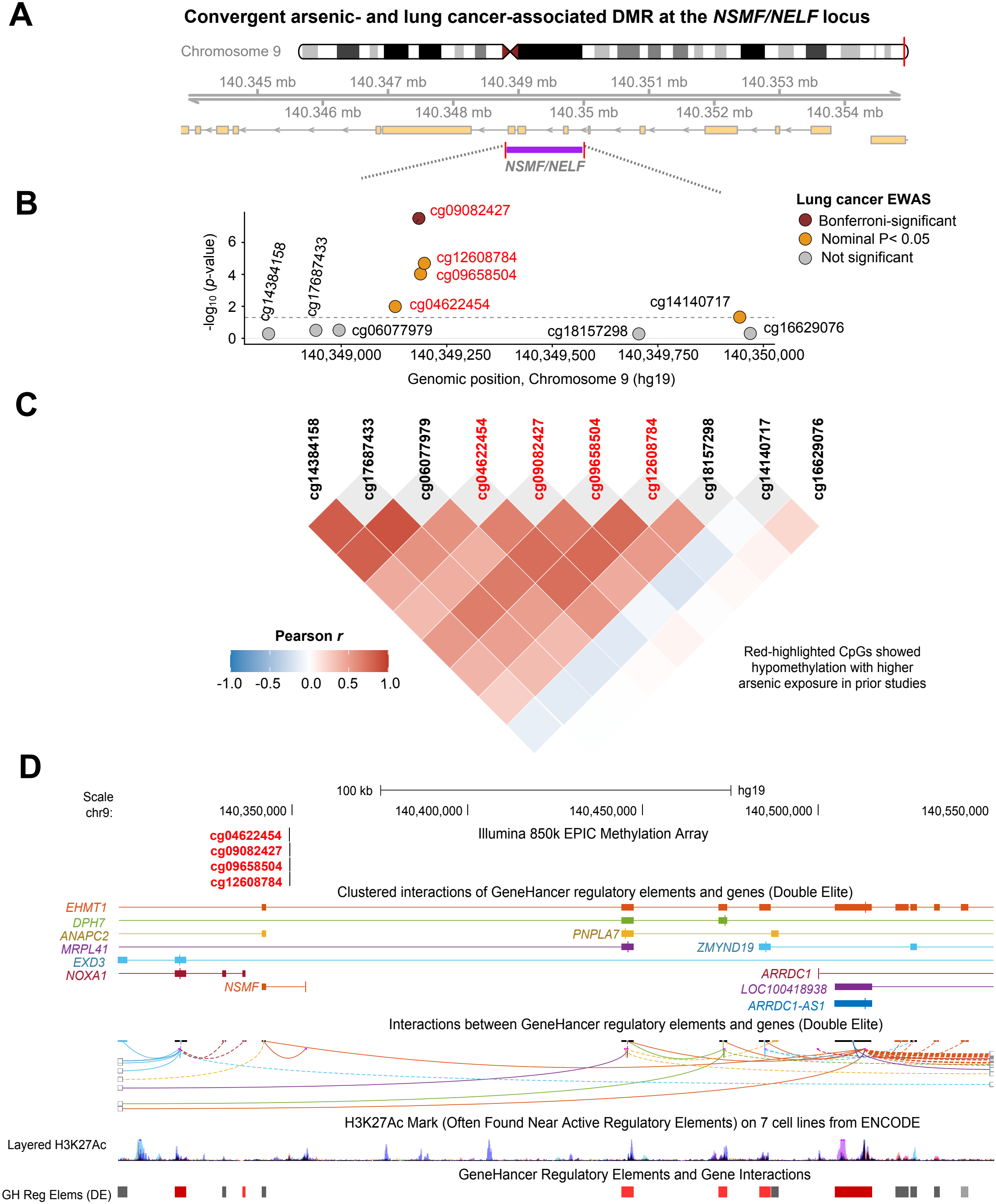
Cross-study overlap at a previously arsenic-associated *NSMF/NELF* DMR. (A) Genomic location of the 10-CpG DMR at the *NSMF/NELF* locus on chromosome 9q34.3. Red CpG labels in panels B-D indicate CpGs previously reported as associated with arsenic exposure at FDR < 0.05. **(B)** CpG-level lung cancer EWAS associations across the DMR. Five of the 10 CpGs showed nominal associations with lung cancer risk (P < 0.05). Among the four CpGs previously reported as hypomethylated with arsenic exposure, cg09082427 passed the Bonferroni threshold in the lung cancer EWAS, and the remaining three were nominally significant; all four showed hypomethylation with lung cancer risk. **(C)** Pairwise methylation correlations among CpGs in the DMR, shown as Pearson correlation coefficients. **(D)** Genomic context of the *NSMF/NELF* DMR. The region overlaps an ENCODE candidate cis-regulatory element marked by H3K27ac and corresponds to a GeneHancer regulatory element with a predicted interaction involving *EHMT1,* which encodes a histone methyltransferase involved in H3K9 methylation. These tracks provide regulatory annotation of the locus.

**Figure 3.**
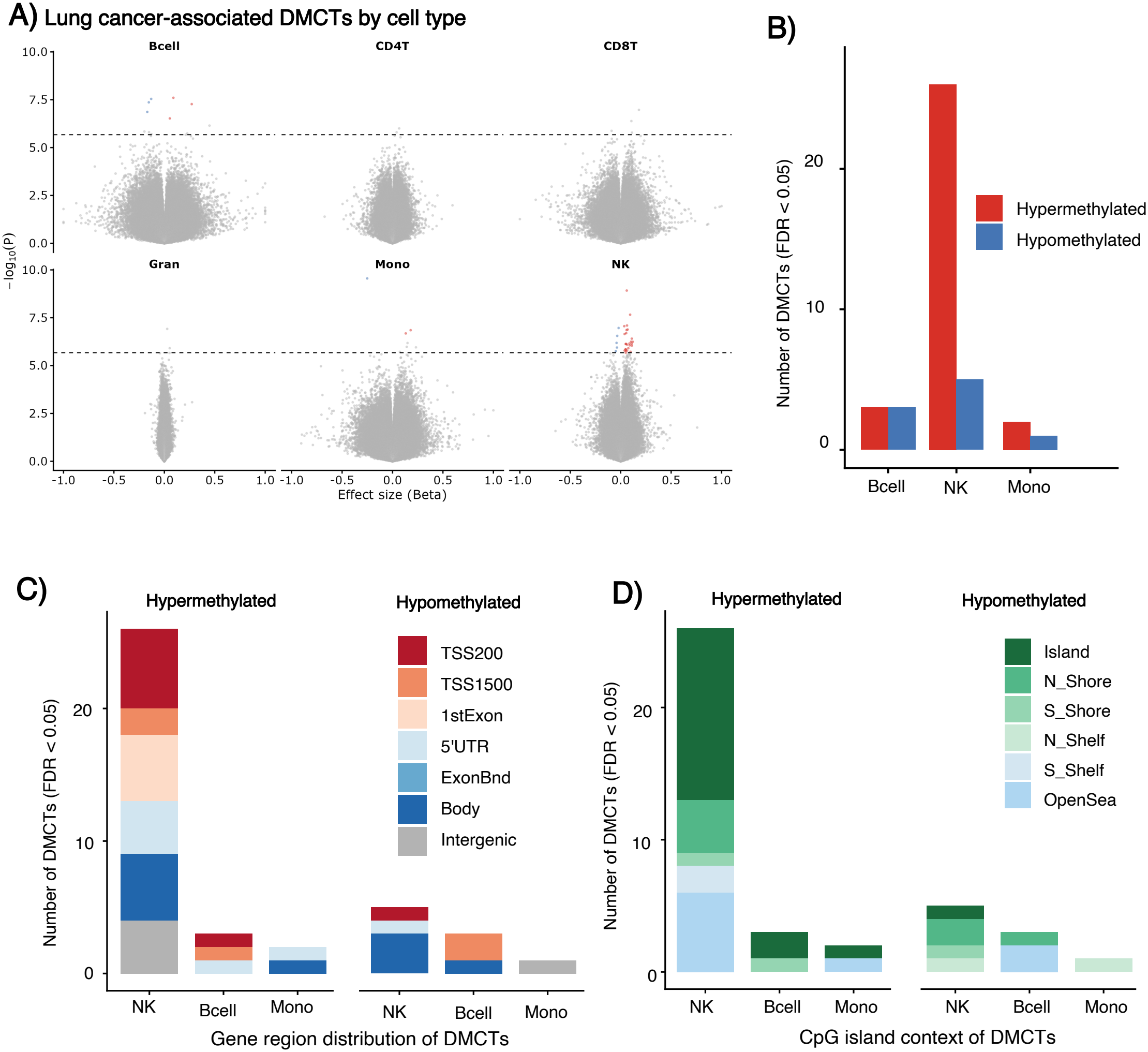
Cell type-specific epigenome-wide association analysis of blood DNA methylation and lung cancer risk. **A,** Volcano plots showing cell type-specific DNA methylation associations with lung cancer risk across major blood cell populations. The x-axis shows the estimated effect size, and the y-axis shows -log□ □-transformed P values. The dashed horizontal line indicates the FDR < 0.05 significance threshold. Differentially methylated cell-type-specific CpGs are highlighted. **B,** Distribution of differentially methylated cell-type-specific CpGs (DMCTs) at FDR < 0.05 across blood cell types. Bars show the number of hypermethylated and hypomethylated DMCTs within each cell type. **C,** Gene-region annotation of DMCTs at FDR < 0.05, stratified by cell type and methylation direction. Stacked bars show the distribution of DMCTs across promoter-associated regions, gene body, exon boundaries, untranslated regions, and intergenic regions. **D,** CpG island context annotation of DMCTs at FDR < 0.05, stratified by cell type and methylation direction. Stacked bars show the distribution of DMCTs across CpG islands, shores, shelves, and open sea regions.

### IRF4 DMR

The lead CpG, cg06223767, lies in a CpG island at the 5’ end of *IRF4*, within a GeneHancer regulatory element and a region of H3K27ac signal (Supplemental Figure 5), about 2.7 kb from rs12203592, the lead variant at a cross-ancestry lung cancer GWAS locus (P=3.33×10^-12^).^22^

### Functional enrichment analysis

eFORGE showed enrichment of top DMPs in DNase I hypersensitive sites across blood, lung, embryonic stem cell and skin contexts, strongest in monocytes, with additional enrichment in NK cells and in lung and skin fibroblasts (Figure 1D, Supplemental Figure 6). IPA identified 62 nominal pathways, eight at the exploratory threshold of FDR<0.20 (Figure 1E, Supplemental Table 4). Top pathways were clustered into protein processing and post-transcriptional regulation (N-linked glycosylation, ARE-mediated mRNA degradation, and the HSP90 chaperone cycle), neuronal and synaptic signaling (NMDA receptor activation, neuropathic pain signaling, and endocannabinoid synapse signaling), and developmental signaling (Sonic Hedgehog signaling).

### Cell type-specific DNAm analysis

We identified 40 cell type-specific differentially methylated CpGs (DMCTs) at FDR<0.05 (Supplemental Table 5): 31 in NK cells (predominantly hypermethylated), six in B cells and three in monocytes, and none in CD4^+^ T cells, CD8^+^ T cells or granulocytes. Two NK-cell DMCTs remained Bonferroni significant: cg02265690 *(AOAH;* β=0.06, P=1.20×10□ □) and cg01924596 (*PDZD2*; β=0.09, P=2.10×10□ □). NK-cell DMCTs were frequently in promoter-proximal regions and CpG islands. The *AOAH* signal, a gene involved in endotoxin detoxification and resolution of pulmonary inflammation,^25^ persisted after excluding its single influential observation (P=4.8×10^-3^), although with a marked rise in P value. Four of the six B-cell DMCTs were Bonferroni significant (*TMCC1*, *HMCES*, *IL1F7*, *EPPK1*), two of them (cg23105068, *HMCES*; cg08467887, *EPPK1*) robust to influence diagnostics. Monocytes contributed the strongest association overall (cg16306070; P=2.79×10□^1^□). The NK-cell and monocyte signals matched the eFORGE enrichment in those cell types.

### Epigenetic aging

DNAm clocks correlated strongly with chronological age (r=0.80 to 0.95; Supplemental Figure 7). Greater age acceleration was associated with higher lung cancer risk across several clocks (Table 3), most strongly for Skin & Blood (OR=1.16, 95% CI 1.10 to 1.23 per year; FDR=2.83x 10 □ □) and IEAA-Hannum (OR= 1.12, 95% CI 1.06 to 1.18; FDR=7.11×10 □□), with positive associations also for Horvath, Hannum, IEAA-Horvath, EEAA and PhenoAge. GrimAge and GrimAge2 were not associated in full analysis. Across strata of time to diagnosis, associations were broadly similar except for the GrimAge clocks, which showed inverse associations in the longer follow-up group.

**Table 3.**
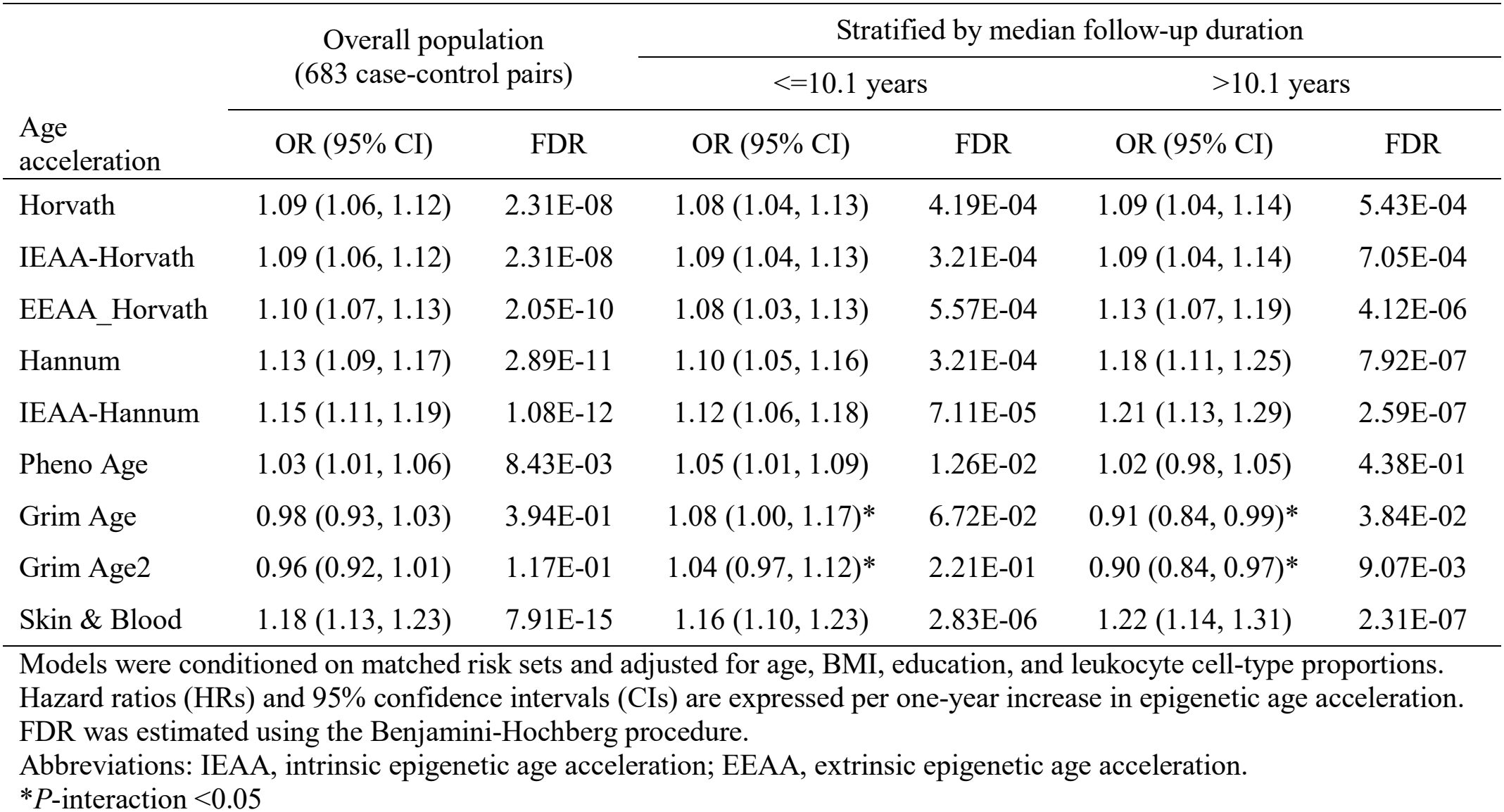
Associations between epigenetic age acceleration and risk of lung cancer in the overall study population and stratified by median follow-up from blood collection to diagnosis in Shanghai Women’s Health Study.

|  | Overall population<br>(683 case-control pairs) |  | Stratified by median follow-up duration |  |  |  |
|  |  |  | <=10.1 years |  | >10.1 years |  |
| Age acceleration | OR (95% CI) | FDR | OR (95% CI) | FDR | OR (95% CI) | FDR |
|---|---|---|---|---|---|---|
| Horvath | 1.09 (1.06, 1.12) | 2.31E-08 | 1.08 (1.04, 1.13) | 4.19E-04 | 1.09 (1.04, 1.14) | 5.43E-04 |
| IEAA-Horvath | 1.09 (1.06, 1.12) | 2.31E-08 | 1.09 (1.04, 1.13) | 3.21E-04 | 1.09 (1.04, 1.14) | 7.05E-04 |
| EEAA_Horvath | 1.10 (1.07, 1.13) | 2.05E-10 | 1.08 (1.03, 1.13) | 5.57E-04 | 1.13 (1.07, 1.19) | 4.12E-06 |
| Hannum | 1.13 (1.09, 1.17) | 2.89E-11 | 1.10 (1.05, 1.16) | 3.21E-04 | 1.18 (1.11, 1.25) | 7.92E-07 |
| IEAA-Hannum | 1.15 (1.11, 1.19) | 1.08E-12 | 1.12 (1.06, 1.18) | 7.11E-05 | 1.21 (1.13, 1.29) | 2.59E-07 |
| Pheno Age | 1.03 (1.01, 1.06) | 8.43E-03 | 1.05 (1.01, 1.09) | 1.26E-02 | 1.02 (0.98, 1.05) | 4.38E-01 |
| Grim Age | 0.98 (0.93, 1.03) | 3.94E-01 | 1.08 (1.00, 1.17)* | 6.72E-02 | 0.91 (0.84, 0.99)* | 3.84E-02 |
| Grim Age2 | 0.96 (0.92, 1.01) | 1.17E-01 | 1.04 (0.97, 1.12)* | 2.21E-01 | 0.90 (0.84, 0.97)* | 9.07E-03 |
| Skin & Blood | 1.18 (1.13, 1.23) | 7.91E-15 | 1.16 (1.10, 1.23) | 2.83E-06 | 1.22 (1.14, 1.31) | 2.31E-07 |

Models were conditioned on matched risk sets and adjusted for age, BMI, education, and leukocyte cell-type proportions. Hazard ratios (HRs) and 95% confidence intervals (CIs) are expressed per one-year increase in epigenetic age acceleration. FDR was estimated using the Benjamini-Hochberg procedure.
Abbreviations: IEAA, intrinsic epigenetic age acceleration; EEAA, extrinsic epigenetic age acceleration.
\**P*-interaction <0.05

## Discussion

In this nested case-control study of 1,369 never-smoking women, pre-diagnostic blood DNAm was associated with lung cancer risk at 44 CpGs (FDR<0.05), seven of them at Bonferroni significance. To our knowledge, this is the largest prospective EWAS of lung cancer restricted to never-smokers, and it addresses East Asian women, a group underrepresented in epigenetic research. The most notable signals were two Bonferroni-significant CpGs, each supported by a concordant regional signal and located at a locus with prior links to exposure or to lung cancer genetics. Specifically, hypomethylation at cg09082427 within a DMR spanning *NSMF/NELF*, a region previously associated with arsenic exposure,^21^ and hypermethylation at cg06223767 within a DMR at *IRF4*, a susceptibility locus in cross-ancestry GWAS, were associated with a higher lung cancer risk.^22^ Cell type-specific analysis placed much of the signal in NK cells and monocytes, and several measures of epigenetic age acceleration were associated with higher risk years before diagnosis. These findings need replication, and because exposures were not measured, they should be considered hypothesis-generating.

The strongest exposure-related signal mapped to *NSMF/NELF*. The Bonferroni-significant CpG cg09082427 was hypomethylated in future cases, and a DMR spanned the locus. Four CpGs in this region (cg09082427, cg12608784, cg09658504, cg04622454) have been associated with arsenic-related hypomethylation in blood,^21^ and all four were hypomethylated in cases (P=1.0×10^-2^ to 3.1×10□□). Arsenic is an established human lung carcinogen,^26^ so this concordance is consistent with an arsenic-responsive region relevant to lung cancer. *NSMF* participates in the DNA replication stress response, and its loss causes chromosomal instability,^27^ which would link altered regulation here to the genomic instability of carcinogenesis.

The regulatory context adds some plausibility. The region has a predicted enhancer-gene interaction with *EHMT1* (Figure 2D), which encodes a histone methyltransferase that catalyzes repressive H3K9 methylation. Arsenic biotransformation draws on the same S-adenosylmethionine methyl-donor pool as cellular methylation reactions, and methyltransferase genes including *EHMT1* have been implicated in arsenic metabolism.^28^ Experimental arsenic exposure increases *EHMT1* expression and H3K9 methylation,^24^ and *EHMT1* is overexpressed in lung carcinomas, where it regulates apoptosis and cell-cycle control.^29^ Exploratory pathway analysis also highlighted Sonic Hedgehog signaling, which arsenic can activate and has been linked to arsenic-induced tumors.^30^ However, the enhancer-gene interaction is predicted, and arsenic exposure was not measured this is cohort.

Arsenic exposure is plausible in this population but unmeasured. Potential sources include contaminated water, soil, arsenic-rich coal combustion and diet.^31^ A national groundwater survey reported a median concentration of 14 µg/L in Shanghai, above the WHO guideline of 10 µg/L,^32^ although groundwater is a limited proxy for the drinking water of an urban population. Alternatively, methylation at these CpGs may respond to environmental agents more broadly, such as air pollution, through shared pathways including oxidative stress and immune-inflammatory activation.^33^ Measured exposure data will be needed to distinguish arsenic from other correlated exposures.

A second signal mapped to *IRF4*. The lead CpG, cg06223767, was hypermethylated in cases and lies in a CpG island at the 5’ end of the gene, within a GeneHancer regulatory element and a region of H3K27ac signal. A four-CpG hypermethylated DMR supported the locus. *IRF4* encodes a transcription factor central to the differentiation and function of lymphoid and myeloid cells, and it is a susceptibility locus in cross-ancestry lung cancer GWAS (lead variant rs12203592, about 2.7 kb from this CpG).^22^ The genetic evidence does not extend to East Asians, however. The lead variant is rare in East Asian participants (effect allele frequency 1%, OR 0.88), and the adenocarcinoma variant rs2316515, about 17 kb away, showed no East Asian association (OR 0.98).^22^ The methylation signal therefore does not reflect known inherited risk in this population. It may instead suggest that *IRF4* regulation contributes to risk through variant-independent mechanisms, a hypothesis requiring replication and expression data, since the functional consequence of hypermethylation at this site is unknown.

Several other FDR-significant DMPs mapped to genes with prior evidence of roles in cancer-relevant biological processes, including the long non-coding RNA *PVT1* (oncogenic activity), *HK1I* (glycolytic metabolism), *NFE2L1* (oxidative stress response), and *AURKAIP1* (mitotic regulation). *PVT1* and *AURKAIP1* also overlapped DMRs. These annotations are post hoc, and gene function inferred from blood may not reflect lung biology, so we regard them as hypothesis-generating. The strongest DMR overlapped *PAX8/PAX8-AS1*, a transcription factor locus involved in differentiation and apoptosis,^34^ and further DMRs mapped to *TERT*, where variation at the *TERT-CLPTM1L* locus is consistently associated with lung cancer risk in never-smokers,^35^ and to the de novo methyltransferase *DNMT3A* (Supplemental table 3). Regional effect sizes were modest, in line with a prior prospective blood EWAS.^8^

Cell type-specific analysis indicated that NK cells contributed most of the bulk-blood signal. Most NK-cell DMCTs were hypermethylated and enriched in CpG islands and promoter-proximal regions, where methylation is most likely to influence transcription, although the associated genes did not converge on a single pathway. The NK-cell and monocyte findings agree with eFORGE enrichment in regulatory regions of these cell types. They also align with our recent finding that DNAm inflammation scores associated with lung cancer were linked to higher NK-cell and CD8^+^ T-cell proportions and IFN-γ signaling.^36^ Of the 44 DMPs here, 35 contribute to four CRP-derived DNAm inflammation scores, four of them to scores associated with lung cancer.^36^ Together these results suggest immune dysregulation before diagnosis, but cell type-specific signals are inferred statistically from bulk data and need confirmation in sorted cells.

The Bonferroni-significant NK-cell signal at *AOAH* is of interest because the encoded enzyme inactivates bacterial endotoxin and contributes to the resolution of pulmonary inflammation,^25^ and occupational endotoxin exposure has been inversely associated with lung cancer risk, possibly through immune stimulation.^37^ This signal was strongly influenced by a single observation, however, and should be interpreted cautiously. B-cell signals at *HMCES* and *EPPK1*, genes involved in DNA repair, inflammation and cancer, were robust to influence diagnostics.

Epigenetic age acceleration was associated with higher lung cancer risk, most strongly for the Skin & Blood and IEAA-Hannum clocks, indicating that accelerated biological aging is detectable years before diagnosis in never-smoking women. The intrinsic epigenetic age acceleration (IEAA) result points to cell-intrinsic epigenetic aging, whereas the extrinsic epigenetic age acceleration (EEAA) association may also reflect age-related immune remodeling not fully removed by cell-type adjustment. The Skin & Blood clock was trained across several tissues, which may make it more informative for blood and epithelial tissues, but this needs confirmation in lung-relevant samples.

GrimAge and GrimAge2 were not associated with risk overall, unlike in our earlier oral-cell analysis of a subset of this cohort, where GrimAge acceleration was positively associated.^14^ Oral epithelial cells are more directly exposed to inhaled agents and may capture aging signals closer to the lung cancer pathway than blood. The inverse association with longer follow-up may reflect competing mortality, because GrimAge predicts mortality^38^ and individuals with high acceleration may die of other causes before developing lung cancer, a recognized consequence of competing risks in aging cohorts.^39^

Strengths include the prospective design, with blood collected a median of 10.1 years before diagnosis, risk-set matching of controls, restriction to lifelong never-smokers, and a population underrepresented in epigenetic research. Associations were largely stable after excluding cases diagnosed within two years of blood draw, which lowers the likelihood that preclinical disease explains the findings, and BACON correction limited bias and inflation. Single-CpG and regional results converged at several loci.

Several limitations apply. These findings have not yet been independently replicated, and replication in independent never-smoking cohorts with measured exposures is warranted. Such initiatives are under way through collaborations across Asia. We had limited data on environmental exposures, including arsenic, secondhand smoke and cooking-related pollutants, so residual confounding and the exposure attribution of the *NSMF/NELF* signal remain uncertain. DNAm was measured in blood rather than lung tissue, so signals may reflect systemic or immune processes rather than the tumor’s cell of origin, and cell type-specific results depend on the accuracy of reference-based deconvolution. Effect sizes were modest, adenocarcinoma accounted for most cases, and the cohort was urban, female and Chinese, which limits generalizability. Integration of DNAm with transcriptomic, proteomic and exposure-biomarker data will be needed to clarify mechanisms.

In conclusion, pre-diagnostic blood DNAm in never-smoking women identified Bonferroni-significant CpGs, each supported by regional analysis, at *NSMF/NELF* and *IRF4*, two loci with prior links to arsenic exposure and to lung cancer genetics. We also found cell type-specific signals in NK cells and monocytes and accelerated epigenetic aging. These findings point to exposure-related, immune and aging pathways in lung cancer among never-smokers, who remain excluded from current screening guidelines.^40^ Replication and functional studies, including expression analyses at *IRF4*, are needed before these markers can be considered for risk stratification.

### Data sharing

All data generated or analyzed during this study are included in this published article and its supplementary information files. For original data, please contact the corresponding author, Mohammad L. Rahman at

## Data Availability

Data sharing: All data generated or analyzed during this study are included in this published article and its supplementary information files. For original data, please contact the corresponding author, Mohammad L. Rahman at

## Acknowledgement

This research was supported by the Intramural Research Program of the National Institutes of Health (NIH). The contributions of the NIH author(s) are considered Works of the United States Government. The findings and conclusions presented in this paper are those of the author(s) and do not necessarily reflect the views of the NIH or the U.S. Department of Health and Human Services

## Ethics approval and consent to participate

All study participants provided written informed consent before being interviewed, and the study protocols were approved by the institutional review boards of all participating institutions (number OH98CN006).

## Submission declaration

All authors have approved this submission and the responsible authorities where the work was conducted have no objection to its publication. The work has not been published previously, is not under consideration elsewhere, and will not be published in the same form in any language, including electronically, without written permission from the copyright holder if accepted.

## Declaration of Generative AI and AI-assisted technologies in the writing process

During the preparation of this work the author used Claude (Sonnet 5.5) to improve readability and language. After using this tool, the author reviewed and edited the content as needed and takes full responsibility for the content of the publication.

## Authorship

N.R., Q.L., W.Z., J.Y.Y.W., and X.O.S. designed the study and oversaw data collection. M.L.R. led the analytical work, including developing the analysis plan, conducting the analyses, interpreting the results, and drafting the manuscript. All authors contributed to the interpretation of the findings, critically revised the manuscript for important intellectual content, and approved the final version. M.L.R. and Q.L. had full access to the study data and serve as guarantors of the work, taking responsibility for the integrity of the data and the accuracy of the analyses. All work reported in this paper was performed by the authors unless otherwise stated.

## Reference

1. Bray F, Laversanne M, Sung H, et al. Global cancer statistics 2022: GLOBOCAN estimates of incidence and mortality worldwide for 36 cancers in 185 countries. CA Cancer J Clin 2024;74(3):229–63. doi: 10.3322/caac.21834 [published Online First: 20240404]

2. Naidu SB, Wisking A, Karoshi A, et al. Risk Factors Associated With Incidence of Lung Cancer in Never-Smokers: A Systematic Review and Meta-Analysis. JTO Clin Res Rep 2025;6(12):100910. doi: 10.1016/j.jtocrr.2025.100910 [published Online First: 20250918]

3. Ding Y, Tao H, Zhu C, et al. Lung cancer in never-smoking females: epidemiology, risk factors and screening. Front Public Health 2026;14:1834538. doi: 10.3389/fpubh.2026.1834538 [published Online First: 20260525]

4. LoPiccolo J, Gusev A, Christiani DC, et al. Lung cancer in patients who have never smoked - an emerging disease. Nat Rev Clin Oncol 2024;21(2):121–46. doi: 10.1038/s41571-023-00844-0 [published Online First: 20240109]

5. Sun S, Schiller JH, Gazdar AF. Lung cancer in never smokers — a different disease. Nature Reviews Cancer 2007;7(10):778–90. doi: 10.1038/nrc2190

6. Fasanelli F, Baglietto L, Ponzi E, et al. Hypomethylation of smoking-related genes is associated with future lung cancer in four prospective cohorts. Nat Commun 2015;6:10192. doi: 10.1038/ncomms10192

7. Sandanger TM, Nøst TH, Guida F, et al. DNA methylation and associated gene expression in blood prior to lung cancer diagnosis in the Norwegian Women and Cancer cohort. Sci Rep 2018;8(1):16714. doi: 10.1038/s41598-018-34334-6 [published Online First: 2018/11/15]

8. Zhao N, Ruan M, Koestler DC, et al. Epigenome-wide scan identifies differentially methylated regions for lung cancer using pre-diagnostic peripheral blood. Epigenetics 2022;17(4):460–72. doi: 10.1080/15592294.2021.1923615

9. Baglietto L, Ponzi E, Haycock P, et al. DNA methylation changes measured in pre-diagnostic peripheral blood samples are associated with smoking and lung cancer risk. Int J Cancer 2017;140(1):50–61. doi: 10.1002/ijc.30431 [published Online First: 2016/09/16]

10. Breeze CE, Wong JYY, Beck S, et al. Diversity in EWAS: current state, challenges, and solutions. Genome Medicine 2022;14(1):71. doi: 10.1186/s13073-022-01065-3

11. Zhao B, Zheng H, Wang S, et al. Change in household fuels dominates the decrease in PM(2.5) exposure and premature mortality in China in 2005-2015. Proc Natl Acad Sci U S A 2018;115(49):12401–06. doi: 10.1073/pnas.1812955115 [published Online First: 20181119]

12. Chen Y, Ye X, Yao Y, et al. Characteristics and sources of PM(2.5)-bound elements in Shanghai during autumn and winter of 2019: Insight into the development of pollution episodes. Sci Total Environ 2023;881:163432. doi: 10.1016/j.scitotenv.2023.163432 [published Online First: 20230412]

13. Rahman ML, Portengen L, Blechter B, et al. Epigenome-wide association study of household air pollution exposure in an area with high lung cancer incidence. Environ Res 2026;292:123690. doi: 10.1016/j.envres.2026.123690 [published Online First: 20260105]

14. Rahman ML, Breeze CE, Shu XO, et al. Epigenome-wide association study of lung cancer among never smokers in two prospective cohorts in Shanghai, China. Thorax 2024;79(8):735–44. doi: 10.1136/thorax-2023-220352 [published Online First: 20240716]

15. Zheng W, Chow WH, Yang G, et al. The Shanghai Women’s Health Study: rationale, study design, and baseline characteristics. Am J Epidemiol 2005;162(11):1123–31. doi: 10.1093/aje/kwi322 [published Online First: 20051019]

16. Houseman EA, Accomando WP, Koestler DC, et al. DNA methylation arrays as surrogate measures of cell mixture distribution. BMC Bioinformatics 2012;13(1):86. doi: 10.1186/1471-2105-13-86

17. van Iterson M, van Zwet EW, Heijmans BT. Controlling bias and inflation in epigenome- and transcriptome-wide association studies using the empirical null distribution. Genome Biol 2017;18(1):19. doi: 10.1186/s13059-016-1131-9 [published Online First: 20170127]

18. Zheng SC, Breeze CE, Beck S, et al. Identification of differentially methylated cell types in epigenome-wide association studies. Nat Methods 2018;15(12):1059–66. doi: 10.1038/s41592-018-0213-x [published Online First: 20181130]

19. Teschendorff AE, Breeze CE, Zheng SC, et al. A comparison of reference-based algorithms for correcting cell-type heterogeneity in Epigenome-Wide Association Studies. BMC Bioinformatics 2017;18(1):105. doi: 10.1186/s12859-017-1511-5 [published Online First: 20170213]

20. Horvath S. DNA methylation age of human tissues and cell types. Genome Biol 2013;14(10):R115. doi: 10.1186/gb-2013-14-10-r115

21. Demanelis K, Argos M, Tong L, et al. Association of Arsenic Exposure with Whole Blood DNA Methylation: An Epigenome-Wide Study of Bangladeshi Adults. Environ Health Perspect 2019;127(5):57011. doi: 10.1289/ehp3849 [published Online First: 20190528]

22. Byun J, Han Y, Li Y, et al. Cross-ancestry genome-wide meta-analysis of 61,047 cases and 947,237 controls identifies new susceptibility loci contributing to lung cancer. Nat Genet 2022;54(8):1167–77. doi: 10.1038/s41588-022-01115-x [published Online First: 20220801]

23. Reichard JF, Puga A. Effects of arsenic exposure on DNA methylation and epigenetic gene regulation. Epigenomics 2010;2(1):87–104. doi: 10.2217/epi.09.45

24. Hong GM, Bain LJ. Sodium arsenite represses the expression of myogenin in C2C12 mouse myoblast cells through histone modifications and altered expression of Ezh2, Glp, and Igf-1. Toxicol Appl Pharmacol 2012;260(3):250–9. doi: 10.1016/j.taap.2012.03.002 [published Online First: 20120309]

25. Gioannini TL, Teghanemt A, Zhang D, et al. Endotoxin-binding proteins modulate the susceptibility of bacterial endotoxin to deacylation by acyloxyacyl hydrolase. J Biol Chem 2007;282(11):7877–84. doi: 10.1074/jbc.M605031200 [published Online First: 20070116]

26. Arsenic, metals, fibres, and dusts. IARC Monogr Eval Carcinog Risks Hum 2012;100(Pt C):11-465.

27. Ju MK, Shin KJ, Lee JR, et al. NSMF promotes the replication stress-induced DNA damage response for genome maintenance. Nucleic Acids Research 2021;49(10):5605–22. doi: 10.1093/nar/gkab311

28. Tellez-Plaza M, Gribble MO, Voruganti VS, et al. Heritability and preliminary genome-wide linkage analysis of arsenic metabolites in urine. Environ Health Perspect 2013;121(3):345–51. doi: 10.1289/ehp.1205305 [published Online First: 20130115]

29. Lee J, Kim K, Ryu TY, et al. EHMT1 knockdown induces apoptosis and cell cycle arrest in lung cancer cells by increasing CDKN1A expression. Mol Oncol 2021;15(11):2989–3002. doi: 10.1002/1878-0261.13050 [published Online First: 20210716]

30. Fei DL, Li H, Kozul CD, et al. Activation of Hedgehog signaling by the environmental toxicant arsenic may contribute to the etiology of arsenic-induced tumors. Cancer Res 2010;70(5):1981–8. doi: 10.1158/0008-5472.Can-09-2898 [published Online First: 20100223]

31. Sun G, Xu Y, Zheng Q, et al. Arsenicosis history and research progress in Mainland China. Kaohsiung J Med Sci 2011;27(9):377–81. doi: 10.1016/j.kjms.2011.05.004 [published Online First: 20110823]

32. Liu X, Yue F-J, Wong WW, et al. Arsenic toxicity exacerbates China’s groundwater and health crisis. Environment International 2025;198:109435. doi: 10.1016/j.envint.2025.109435

33. Rider CF, Carlsten C. Air pollution and DNA methylation: effects of exposure in humans. Clin Epigenetics 2019;11(1):131. doi: 10.1186/s13148-019-0713-2 [published Online First: 20190903]

34. Lang D, Powell SK, Plummer RS, et al. PAX genes: roles in development, pathophysiology, and cancer. Biochem Pharmacol 2007;73(1):1–14. doi: 10.1016/j.bcp.2006.06.024 [published Online First: 20060814]

35. Shi J, Shiraishi K, Choi J, et al. Genome-wide association study of lung adenocarcinoma in East Asia and comparison with a European population. Nature Communications 2023;14(1):3043. doi: 10.1038/s41467-023-38196-z

36. Rahman ML, Gargapati A, Hurwitz LM, et al. Epigenetic inflammation signatures and lung cancer risk among never-smoking women: a nested case-control study. medRxiv 2026:2026.04.27.26351864. doi: 10.64898/2026.04.27.26351864

37. Lenters V, Basinas I, Beane-Freeman L, et al. Endotoxin exposure and lung cancer risk: a systematic review and meta-analysis of the published literature on agriculture and cotton textile workers. Cancer Causes Control 2010;21(4):523–55. doi: 10.1007/s10552-009-9483-z [published Online First: 20091212]

38. Lu AT, Quach A, Wilson JG, et al. DNA methylation GrimAge strongly predicts lifespan and healthspan. Aging (Albany NY) 2019;11(2):303–27. doi: 10.18632/aging.101684

39. Hernán MA. The hazards of hazard ratios. Epidemiology 2010;21(1):13–5. doi: 10.1097/EDE.0b013e3181c1ea43

40. Krist AH, Davidson KW, Mangione CM, et al. Screening for Lung Cancer: US Preventive Services Task Force Recommendation Statement. Jama 2021;325(10):962–70. doi: 10.1001/jama.2021.1117

