## Supplemental methods for "Pre-diagnostic blood DNA methylation signatures associated with lung cancer risk in never-smoking women"

**Study population**

The Shanghai Women’s Health Study (SWHS) is a population-based prospective cohort that enrolled 74,941 women aged 40–70 years in urban Shanghai between 1996 and 2000, with a participation rate of 92.7%.^1^ Participants completed in-person interviews at enrollment and follow-up, providing information on demographics, lifestyle, diet, and environmental and occupational exposures. Incident cancer diagnoses were ascertained through in-person follow-up surveys administered every 2–3 years and annual record linkage with the Shanghai Cancer Registry and Vital Statistics Unit.

The present nested case-control study included incident lung cancer cases identified during follow-up and individually matched controls selected from cohort members who remained cancer-free at the time of the matched case’s diagnosis. Controls were matched to cases on date of birth, within ±3 months, and date of blood collection. All participants were lifelong never-smokers with available enrollment blood samples. Written informed consent was obtained from all participants, and the study was approved by the relevant institutional review boards at Vanderbilt University Medical Center and local Chinese institutions.

**DNA methylation array processing**

Raw IDAT files were imported using the ChAMP package in R version 4.1, specifying array type as EPIC.^2^ When mixed probe counts were detected across IDAT files, consistent with mixed EPIC array versions, only probes common to all samples were retained. Initial quality-control plots, including multidimensional scaling plots and methylation density plots, were generated before and after filtering to assess sample and probe quality.

Probe filtering was performed. Probes were removed for detection P value >0.01, bead count <3 in ≥5% of samples, non-CpG probes, SNP-overlapping probes based on Zhou et al., multi-mapping probes based on Nordlund annotations, and sex-chromosome probes. In SWHS, filtering removed 66,597 probes for detection P value, 1,061 for bead count, 2,449 non-CpG probes, 87,808 SNP-overlapping probes, 11 multi-mapping probes, and 15,710 sex-chromosome probes, leaving 692,282 probes for analysis. Beta values of zero or one were replaced with the smallest positive value or largest sub-unity value, respectively, to permit downstream logit transformation.

Sample-level quality control was performed using ChAMP default thresholds. Samples with a missing probe rate >5%, defined as detection P value >0.01 in ≥5% of probes, were excluded. One sample with a failed read was excluded prior to import. Beta values were normalized using the Beta-Mixture Quantile method implemented in ChAMP to correct probe-type bias between Infinium Type I and Type II probes.^3^ After quality controls, 1,397 unique samples (686 cases and 683 controls) remained for analysis.

**Cell-type composition estimation**

Leukocyte cell-type proportions were estimated from the normalized, deduplicated beta-value matrix using champ.refbase, which implements the EpiDISH constrained projection algorithm with a blood-cell reference panel.^4 5^ Six cell types were estimated: B cells, natural killer cells, CD4⁺ T cells, CD8⁺ T cells, monocytes, and granulocytes. Estimated proportions were merged with phenotype data and verified by sample identifier. In EWAS models, granulocytes were omitted as the reference category to avoid multicollinearity.

**Batch effect assessment and correction**

ComBat correction was applied using Illumina slide as the batch variable.^6^ Case-control status, age, body mass index, education, and sample plate were specified as protected variables to prevent removal of biological and study-relevant variation during correction. Logit-transformed beta values were used for ComBat correction. Surrogate variable analysis was applied to the ComBat-corrected M-value matrix to identify latent axes of variation not captured by measured covariates. The full model included case-control status, age, body mass index, education, and estimated leukocyte proportions; the null model excluded case-control status. The number of surrogate variables was estimated using the Leek method and an elbow criterion applied to the proportion of residual variance explained by successive principal components of the null-model residual matrix. Seven surrogate variables were retained in the primary model.

***Calculation of epigenetic aging biomarkers***

Epigenetic age was estimated using the Horvath online calculator.^7^ Nine epigenetic clocks were computed: HorvathAge, HannumAge, PhenoAge, GrimAge, GrimAge2, and Skin & Blood Age, along with their derived age acceleration measures. Age acceleration for each clock was defined as the residual from regressing clock-estimated age on chronological age at blood draw, with positive values indicating faster biological aging than expected. For the Horvath and Hannum clocks, both intrinsic epigenetic age acceleration (IEAA), which adjusts for blood cell composition, and extrinsic epigenetic age acceleration (EEAA), which incorporates age-related immune cell shifts, were additionally computed.

**Epigenome-wide association analysis**

M-values, calculated as logit-transformed beta values, were used as the dependent variable in probe-wise EWAS models. Robust linear regression was performed using MM-estimation implemented in the rlm function from the MASS package. Heteroscedasticity-consistent sandwich standard errors were computed using the sandwich and lmtest packages. The primary model included case-control status, age, body mass index, education, estimated leukocyte proportions, and seven surrogate variables. To reduce potential reverse causation from subclinical disease, cases diagnosed within two years of blood collection were excluded, and the primary model was re-estimated.

Effect estimates and standard errors from each EWAS model were submitted to the BACON algorithm, which estimates the empirical null distribution of test statistics using a three-component Gaussian mixture model.^8^ BACON-corrected effect estimates, standard errors, z-statistics, and P values were computed for all probes. Genomic inflation factors were calculated as the ratio of the median observed chi-square statistic to the expected median under the null. Multiple testing was controlled using a Bonferroni threshold of P < 7.2 × 10⁻⁸ and the Benjamini–Hochberg false discovery rate.^9^ All reported EWAS associations are based on BACON-corrected P values.

CpG sites reaching FDR < 0.05 in the primary EWAS model were evaluated in additional analyses. Conditional logistic regression was performed within matched case-control sets using the clogit function from the survival package, with adjustment for age, body mass index, education, and estimated leukocyte proportions. M-values were standardized before modeling, and results are reported as odds ratios per standard deviation increase in methylation. Under the risk-set sampling design, odds ratios from conditional logistic regression estimate the corresponding hazard ratios (HR).

EWAS results are presented in Manhattan plots and quantile-quantile plots based on BACON-corrected P values, with Bonferroni-significant CpGs highlighted and top-ranked probes labeled. QQ plots included 95% confidence bands and genomic inflation factor annotations. Heatmaps were generated for top CpGs using row-scaled beta values truncated at ±5 standard deviations and annotated by case-control status. Case-control methylation distributions were visualized using violin plots with embedded boxplots. Effect-size consistency across models was assessed using forest plots of BACON-adjusted effect estimates and 95% confidence intervals.

For time-stratified analyses, cases were dichotomized at the median time from blood collection to lung cancer diagnosis, and matched sets were assigned to early or late strata based on the case’s diagnosis timing. Conditional logistic regression was performed within each stratum, and heterogeneity between strata was tested using a z-test comparing stratum-specific log-odds ratios and standard errors. FDR correction was applied to heterogeneity P values. Additional follow-up analyses tested CpG-by-cell-type interactions for granulocytes, monocytes, and CD4⁺ T cells, and stratified associations by secondhand smoke exposure and DNA methylation-predicted smoking pack-years. Standardized M-values for top CpGs were visualized using heatmaps annotated by case-control status.

**Pathway Enrichment Analysis:**

Canonical pathway enrichment was performed using Ingenuity Pathway Analysis (IPA; QIAGEN Inc.). Genes annotated to CpGs associated with lung cancer risk at a suggestive threshold of p < 5×10⁻⁵ (177 unique gene names) were submitted for Core Analysis using IPA's default reference gene set and a Human biological species filter. Canonical pathway significance was assessed by right-tailed Fisher's exact test overrepresentation analysis. FDR (Benjamini-Hochberg) was calculated across all tested canonical pathways; pathways were then filtered to those with at least 3 overlapping genes, and pathways meeting this criterion with FDR < 0.20 were considered noteworthy for exploratory interpretation.

**eFORGE Analysis**

Tissue- and cell type-specific regulatory enrichment was assessed using eFORGE v2.0.^10^ Top 1000 CpGs associated with lung cancer risk were tested for overlap enrichment with DNase I hypersensitivity hotspots across 1369 samples using default parameters. Enrichment was quantified by binomial test p-value; a q-value (FDR) < 0.01 was considered highly significant and q < 0.05 was considered significant.

**Differentially methylated region analysis**

Differentially methylated regions were identified using DMRcate.^11^ CpG-level statistics were derived on M-values using a limma-based linear model, adjusting for the same covariates and SVs described above. Regions were defined by spatially clustered CpGs showing evidence of differential methylation. Significant DMRs were defined using DMRcate Fisher FDR < 0.05. DMRs were ranked by DMRcate Fisher P-value (corrected for multiple testing). Regions with Fisher P < 0.05 were considered statistically significant. CpGs within significant DMRs were annotated to genes and genomic features using the IlluminaHumanMethylationEPIC annotation package.

Significant CpG sites and CpGs within significant DMRs were annotated to genomic features, including chromosomal position, gene name, CpG island context, gene region, and regulatory feature group, using the IlluminaHumanMethylationEPICanno.ilm10b4.hg19 annotation package.

**Cell-type-specific Differentially Methylated CpG (DMC) Analysis**

To assess whether the observed bulk methylation associations with lung cancer were driven by epigenetic changes within specific leukocyte populations, we applied the CellDMC algorithm implemented in EpiDISH (v2.10.0).^4 12^ CellDMC extends standard epigenome-wide association analysis by modeling an interaction between the phenotype of interest and each estimated cell-type proportion at every CpG site, thereby enabling inference about cell-type-specific methylation differences from bulk blood data without requiring physical cell sorting.

The analysis was conducted on beta-value matrices (probes x samples) using the same ComBat-corrected data as the primary EWAS. The cell-type proportion matrix included all six estimated leukocyte fractions: B cells, NK cells, CD4+ T cells, CD8+ T cells, monocytes, and granulocytes. The covariate matrix supplied to CellDMC included age at baseline, BMI, education, and seven surrogate variables, mirroring the adjustment structure of the primary model. BH-FDR correction was applied within each cell type across all 692,282 tested CpGs. Bonferroni correction was additionally applied within each cell type to identify the most stringent significant hits.

Cell type-specific differentially methylated CpGs (DMCTs) were defined as CpGs reaching FDR < 0.05 with a non-zero directional call assigned by CellDMC (1 = hypermethylated in cases, -1 = hypomethylated in cases). Significant CpGs were annotated to genomic features using the Illumina EPIC array annotation (IlluminaHumanMethylationEPICanno.ilm10b4.hg19). Promoter-associated regions were defined as CpGs annotated to TSS200, TSS1500, 1stExon, or 5'UTR. Overlap between CellDMC-significant CpGs and the primary EWAS top hits (FDR < 0.05 after BACON correction) was assessed using exact probe identifier matching.

To determine whether individual influential observations disproportionately drove the significant associations, we performed an influence-based sensitivity analysis on all FDR-significant DMCTs. For each association, we fit a linear model reproducing the CellDMC design, methylation regressed on all six cell-type fractions, their interactions with case–control status, and the same covariates (age, BMI, education, and surrogate variables 1–7), and confirmed that the interaction p-value from this model reproduced the corresponding CellDMC p-value. Cook's distance was computed for every observation to quantify its influence on the fitted model. Observations exceeding the conventional large-sample threshold (Cook's D > 1) were identified as influential. For each association, the model was refit after excluding observations with Cook's D > 1, and associations retaining nominal significance (P < 0.05) were considered robust to individual-observation influence. As confirmation, each association was additionally refit using CellDMC after excluding the same influential observations, and the two approaches yielded identical robustness classifications.

**Epigenetic clock and biological aging analyses**

Associations between standardized age acceleration measures and lung cancer and lung adenocarcinoma risk were estimated using conditional logistic regression within matched sets, adjusting for body mass index, education, and estimated leukocyte proportions. Results are reported as odds ratios per standard deviation increase in age acceleration. Analysis for overall lung cancer were stratified by time from blood collection to diagnosis, dichotomized at the case median; effect modification was assessed by the Wald test for an interaction term between DNAm age and the follow-up time category. CpG constituents of each clock were cross-referenced with top EWAS loci, and directional consistency between EWAS effect estimates and clock CpG loadings was summarized for overlapping probes.

All statistical analyses were conducted in R version 4.5.1.

**Supplemental Figure 1. Estimated leukocyte cell-type proportions by case-control status in the Shanghai Women's Health Study**. Violin plots with embedded boxplots showing the distribution of estimated leukocyte cell-type proportions (y-axis) for those who developed lung cancer (red) and controls (blue) (x-axis). Cell-type proportions were estimated from DNA methylation data using the EpiDISH method. The center line of the boxplot represents the median, the box represents the interquartile range, and the whiskers extend to 1.5 times the interquartile range.

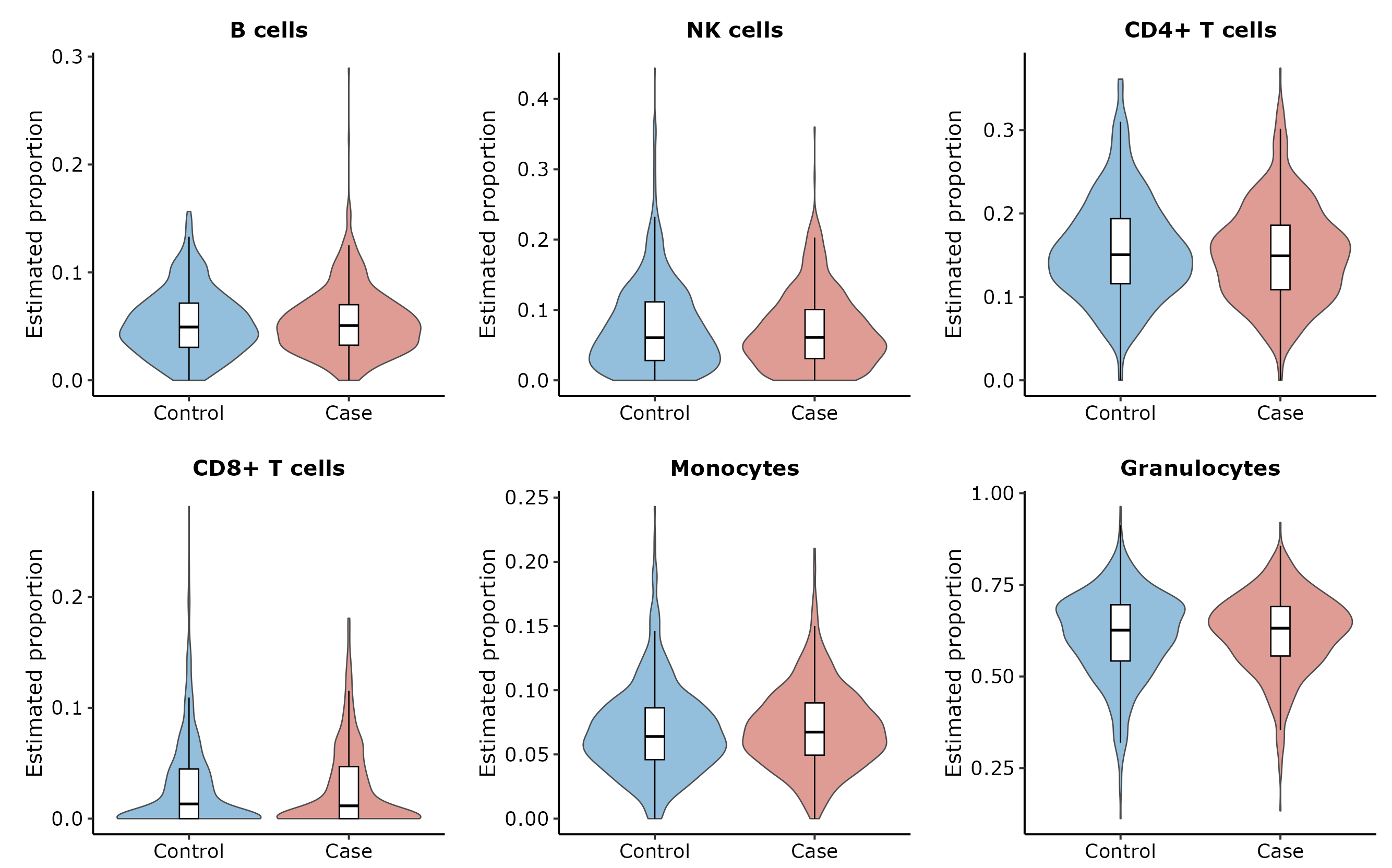

**Supplemental Figure 2. Surrogate Variable Analysis Elbow Plot for Residual Principal Components**

Elbow plot showing the proportion of residual variance explained by each principal component (PC) derived from surrogate variable analysis (SVA) of the methylation data. Seven surrogate variables (SVs) were selected using the Leek method with lambda sweep optimization to identify the number of SVs that minimized the false discovery rate while preserving biological signal. The orange dotted line marks PC6, the default threshold from the Leek method. The red dashed line at PC7 (labeled "primary") indicates the elbow point selected for analysis based on optimized selection via lambda sweep. These seven SVs were included as adjustment variables in the epigenome-wide association analysis models along with age, BMI, education, and leukocyte cell-type proportions to control for hidden confounding and technical variation.

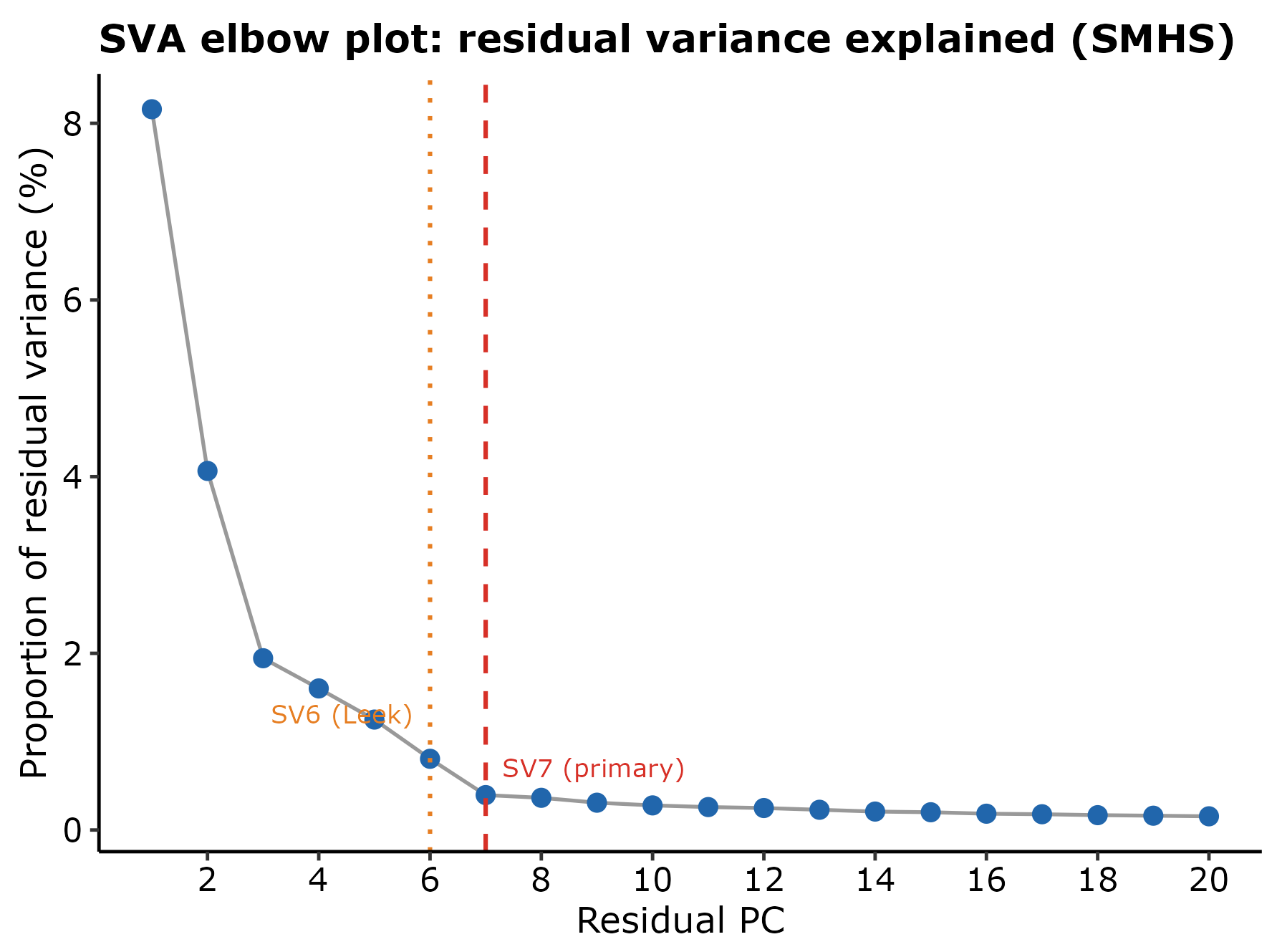

**Supplemental figure 3**. **Distribution of DNAm beta values at epigenome-wide significant CpG sites (FDR < 0.05) by case-control status in the Shanghai Women's Health Study.**

Each panel shows the distribution of DNAm (beta values, y-axis) for those who developed lung cancer (red) and controls (blue) (x-axis) at CpG sites significant at FDR < 0.05 in the primary EWAS model. Violin plots display the full distribution of beta values and embedded boxplots show the median and interquartile range.

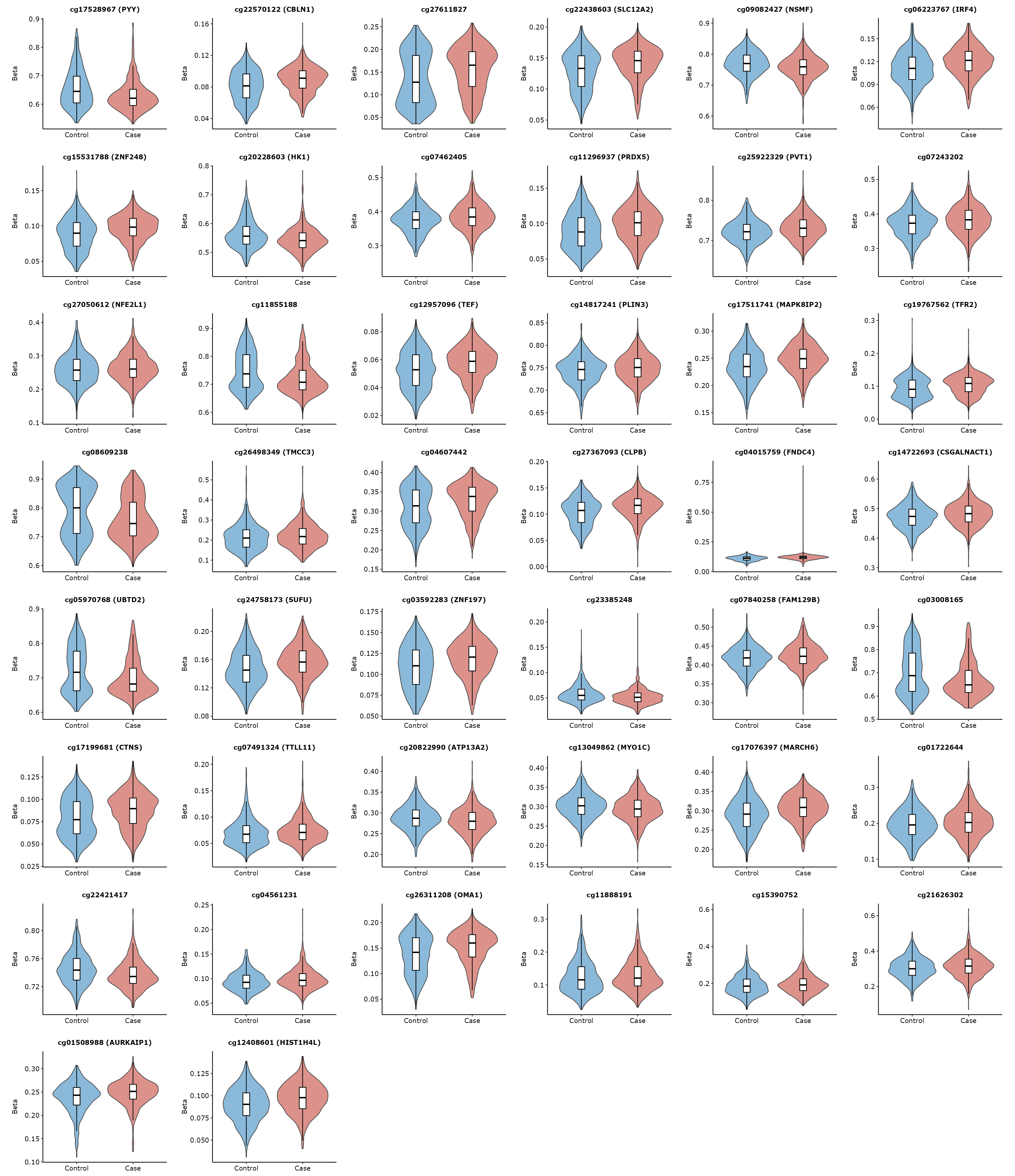

**Supplemental figure 4**. **Pairwise correlations among CpG methylation levels within the NSMF/NELF DMR. Colors and values indicate Pearson correlation coefficients.**

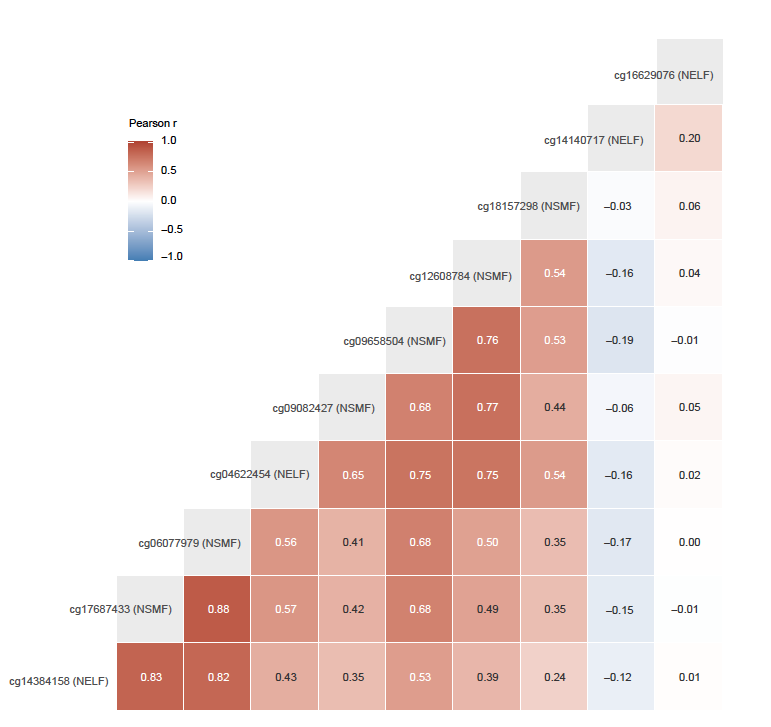

**Supplemental figure 5. Supplemental Figure 5. Genomic and regulatory context of the IRF4 DMR.** (A) Location of the IRF4 DMR (chr6:393,110–394,073, hg19; purple bar) and CpG-specific differences in mean methylation (β value) between lung cancer cases and controls (cases − controls). The dashed line indicates no difference. The lead CpG, cg06223767, was hypermethylated in cases (M-value β=0.062; P=3.64×10⁻⁸). (B) UCSC Genome Browser view of the region showing Illumina EPIC probes (cg06223767 in red), the CpG island, GENCODE gene models, GTEx IRF4 expression, GeneHancer regulatory elements, layered H3K27ac from seven ENCODE cell lines, and common variants and GWAS Catalog associations (all traits). The DMR lies within a CpG island at the 5′ end of IRF4, within a GeneHancer element ([GH06J000390]). rs12203592, an IRF4 variant reported in a cross-ancestry lung cancer GWAS (Byun et al., Nat Genet 2022), lies about 2.2 kb downstream of the DMR.

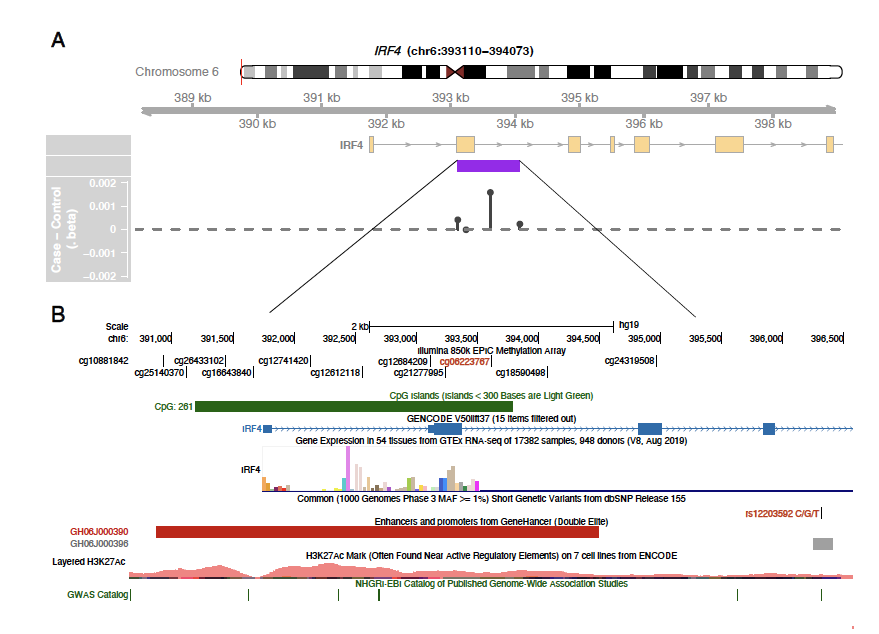

**Supplemental figure 6**. **eFORGE enrichment of lung cancer–associated DMPs in DNase I hypersensitive sites across cell and tissue types.** Points show enrichment significance for each DHS dataset, expressed as −log₁₀ binomial *P* value. Colors indicate FDR significance categories (*q* < 0.01, *q* < 0.05, or non-significant). Enrichment was strongest in blood monocytes and was also observed in NK cells, lung fibroblasts, and epithelial-related skin cell types, including keratinocytes.

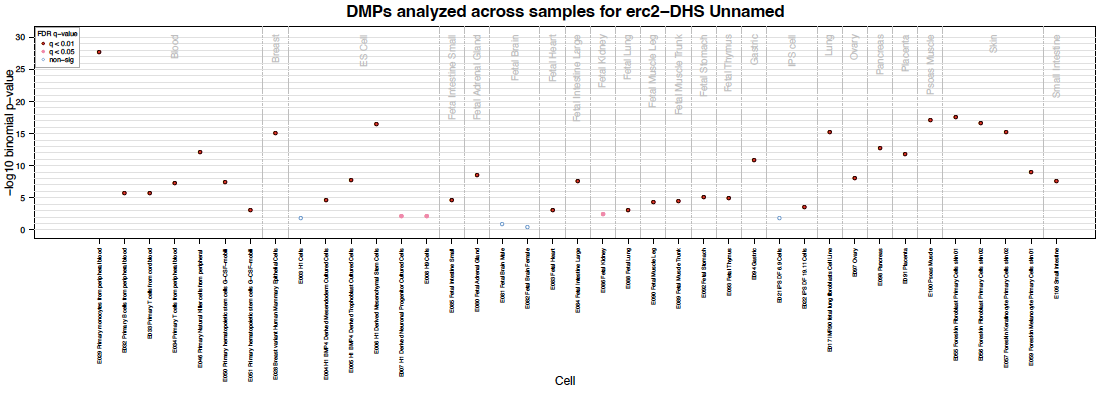

**Supplemental Figure 7. Correlations between DNA methylation age estimates and chronological age.** Scatterplots show chronological age versus DNAm age estimated using the Horvath, Hannum, PhenoAge, GrimAge, GrimAge2, and Skin & Blood clocks. Red lines indicate linear regression fits, and Pearson correlation coefficients (r) are shown in each panel.

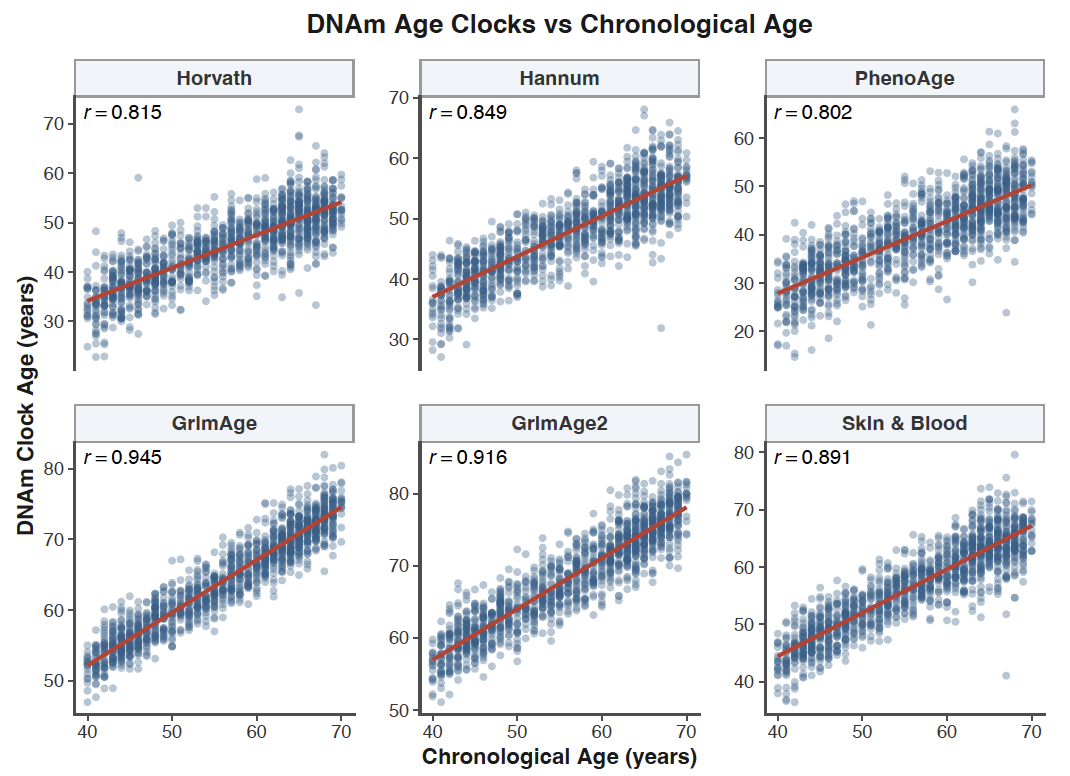

**Reference**

1. Zheng W, Chow WH, Yang G, et al. The Shanghai Women's Health Study: rationale, study design, and baseline characteristics. *Am J Epidemiol* 2005;162(11):1123-31. doi: 10.1093/aje/kwi322 [published Online First: 20051019]

2. Tian Y, Morris TJ, Webster AP, et al. ChAMP: updated methylation analysis pipeline for Illumina BeadChips. *Bioinformatics* 2017;33(24):3982-84. doi: 10.1093/bioinformatics/btx513

3. Teschendorff AE, Marabita F, Lechner M, et al. A beta-mixture quantile normalization method for correcting probe design bias in Illumina Infinium 450 k DNA methylation data. *Bioinformatics* 2013;29(2):189-96. doi: 10.1093/bioinformatics/bts680 [published Online First: 20121121]

4. Teschendorff AE, Breeze CE, Zheng SC, et al. A comparison of reference-based algorithms for correcting cell-type heterogeneity in Epigenome-Wide Association Studies. *BMC Bioinformatics* 2017;18(1):105. doi: 10.1186/s12859-017-1511-5

5. Houseman EA, Accomando WP, Koestler DC, et al. DNA methylation arrays as surrogate measures of cell mixture distribution. *BMC Bioinformatics* 2012;13(1):86. doi: 10.1186/1471-2105-13-86

6. Price EM, Robinson WP. Adjusting for Batch Effects in DNA Methylation Microarray Data, a Lesson Learned. *Front Genet* 2018;9:83. doi: 10.3389/fgene.2018.00083 [published Online First: 20180316]

7. Horvath S. DNA methylation age of human tissues and cell types. *Genome Biol* 2013;14(10):R115. doi: 10.1186/gb-2013-14-10-r115

8. van Iterson M, van Zwet EW, Heijmans BT. Controlling bias and inflation in epigenome- and transcriptome-wide association studies using the empirical null distribution. *Genome Biol* 2017;18(1):19. doi: 10.1186/s13059-016-1131-9 [published Online First: 20170127]

9. Hochberg Y, Benjamini Y. More powerful procedures for multiple significance testing. *Stat Med* 1990;9(7):811-8. doi: 10.1002/sim.4780090710

10. Breeze CE, Reynolds AP, van Dongen J, et al. eFORGE v2.0: updated analysis of cell type-specific signal in epigenomic data. *Bioinformatics* 2019;35(22):4767-69. doi: 10.1093/bioinformatics/btz456

11. Peters TJ, Buckley MJ, Statham AL, et al. De novo identification of differentially methylated regions in the human genome. *Epigenetics & Chromatin* 2015;8(1):6. doi: 10.1186/1756-8935-8-6

12. Zheng SC, Breeze CE, Beck S, et al. Identification of differentially methylated cell types in epigenome-wide association studies. *Nat Methods* 2018;15(12):1059-66. doi: 10.1038/s41592-018-0213-x [published Online First: 20181130]
